# Innate-like mucosal-associated invariant T cell activation and enhanced granzyme B effector potential characterise pediatric dengue infection

**DOI:** 10.64898/2026.12.08.26369931

**Authors:** Abdul R. Anshad, Amudhan Murugesan, Muthuvel Atchaya, Shanmugam Saravanan, Pachamuthu Balakrishnan, Yean K Yong, Vignesh Sounderrajan, T. Thangam, Subha Prakashini Rajinikanth, Hari Balaji, Sivadoss Raju, Sakthivel Govindaraj, Sivasankaran M Ponnan, Vijayakumar Velu, Krupakar Parthasarathy, Marie Larsson, Esaki M. Shankar

## Abstract

**Background:** Mucosal-associated invariant T (MAIT) cells are innate-like lymphocytes involved in early immune responses. Although MAIT-cell activation has been reported in dengue virus infection, their phenotype and function in children with primary or secondary dengue remain poorly characterised.

**Methods:** We investigated peripheral blood mononuclear cells from 22 children with dengue (nine primary and 13 secondary infections) and 12 age-matched healthy controls using multiparametric flow cytometry. CD8+ MAIT cells were identified by CD3, CD4, CD8, CD161 and TCR iVα7.2 expression. CD38 and CD69 co-expression and PD-1 expression were assessed. Granzyme B (GZB) and TNF-α expression were evaluated following polyclonal stimulation with PMA/ionomycin.

**Results:** The frequency of CD38+CD69+ MAIT cells was significantly higher in both primary and secondary dengue infections compared with healthy controls. PD-1 expression in MAIT cells was not significantly different between groups. Following PMA/ionomycin stimulation, the frequencies of GZB-expressing MAIT cells were significantly higher in both primary and secondary dengue compared with healthy controls, whereas TNF-α expression remained comparable. Conventional CD8+ T cells also exhibited increased GZB expression. No significant differences in the investigated MAIT-cell parameters were observed between children with and without dengue warning signs.

**Conclusion:** In this cross-sectional pediatric cohort, acute dengue infection is associated with greater activation of phenotypically defined CD8+ MAIT cells and a higher frequency of granzyme B+ cells after PMA/ionomycin stimulation in both primary and secondary infection. These responses were observed in both primary and secondary infections. However, their relationship with clinical severity remains undetermined. Further longitudinal and antigen-specific investigations are warranted to clarify the functional contribution of MAIT cells to dengue-associated immune responses.

## Introduction

Dengue, a vector-borne disease transmitted by Aedes mosquitoes, remains a major health and economic burden in the tropical and subtropical regions, with half the global population living in areas at risk for dengue (1). The pathogenesis and immune response remain incompletely characterised (2,3). Dengue has a wide range of clinical manifestations varying from asymptomatic or febrile illness to severe dengue accompanied by thrombocytopenia and organ failure (4). WHO 2009 guidelines classify dengue into (i) dengue with warning signs, DWS+; (ii) dengue without warning signs, DWS-; and (iii) severe dengue (SD) (5). Early diagnosis and recognition of clinical risk are important for patient management (5,6). Identifying surrogate markers of dengue severity is critical for effective clinical management, particularly in pediatric patients, who display distinct clinical manifestations and laboratory characteristics compared with adults (7).

Dengue virus circulates as four antigenically distinct serotypes. Immune cross-reactivity can increase the risk of severe disease during heterologous dengue infection (2). Studies have illustrated a close correlation between dengue severity and T cell functions (8). CD8+ T cells produce pro-inflammatory and anti-viral cytokines, while CD4+ T cells enhance B cell and CD8+ T cell responses, besides promoting memory cell expansion in dengue infection (9).

Mucosal-associated invariant T cells (MAIT) are a subset of innate-like T cells, constitute 1-10% of circulating T cells, and have been implicated in the immune responses to dengue infection (10–12). MAIT cells express a semi-invariant TCR using iVα7.2, and can be identified by the expression of the same in conjunction with CD161 or the IL-18 receptor (10). MAIT cells recognise vitamin B2 (riboflavin) metabolites presented on MHC class I-related molecule MR1, and upon activation, produce pro-inflammatory cytokines such as IFN-γ, TNF-α and IL-17.

MAIT cells exhibit cytotoxic activity via expression of GZB and perforin (13–15). Unlike conventional T cells, activation and expression of MAIT cells merit further exploration, as studies have reported contrasting results in the dengue convalescent and febrile phases (10,16). Understanding how MAIT cells behave during pediatric dengue infection, including their activation, cytokine production, and cytotoxic activity, could provide valuable insights into the immune mechanisms underlying disease severity and contribute to the development of biomarkers for predicting severe outcomes. Here, we investigated the phenotypic and functional characteristics of MAIT cells in pediatric dengue patients by flow cytometry. We examined whether CD8+ MAIT cell phenotype and effector readouts differed by clinical warning-sign status. Our study extends existing observations of CD8+ MAIT-cell activation in dengue infection by examining the phenotypic and cytotoxic characteristics of the cells in pediatric primary and secondary infections, alongside conventional T-cell responses and clinical warning-sign classification.

## Methods

### Ethics approval

The study was conducted in accordance with the International Conference on Harmonisation Guidelines and the Declaration of Helsinki (1964). The protocol for the study was reviewed and approved by the Institutional Ethical Committee of Theni Medical College, Tamil Nadu (Ref. No. 1515/MEIII/21-4). Written consent was obtained from all the participants and also the parents of pediatric participants.

### Pediatric population and clinical specimens

All the cases were confirmed positive by a licensed clinician based on symptoms and further confirmed by either dengue IgM testing or RT-PCR positivity. Five millilitres of blood sample were collected by a phlebotomist using a K2 EDTA tube (Cat. No.: 367863, BD India, Haryana, India).

### Classification of primary/secondary pediatric dengue

PanBio dengue IgM (Catalogue number:01PE20, Abbot, USA) and PanBio dengue IgG (Cat. No.: 01PE10, Abbot, USA) were used for the characterisation of anti-dengue IgM and anti-dengue IgG samples. The samples were diluted 1: 100 in both assays. For the IgM assay, samples with values greater than 11 PanBio units were considered positive, whereas samples with values greater than 22 PanBio units were considered positive for the anti-dengue IgG assay. Primary and secondary pediatric dengue infections were identified using the (IgM/IgG) ratio. Unless otherwise mentioned, primary dengue infections were those with an IgM/IgG ratio higher than 1.2, and secondary infections were those with an IgM/IgG ratio less than or equal to 1.2 (17,18).

### Peripheral blood mononuclear cells

PBMCs were isolated from whole blood using the protocol described elsewhere (19). Cell viability was determined using 0.4% Trypan blue vital staining. Purified PBMCs were stored using Bambanker freezing media (Cat. No.: BB02, NIPPON Genetics, Germany) and stored at −80°C. The thawed cells were maintained in RPMI (Cat. No.: AL162A, HiMedia, Mumbai, India) complete medium enriched with 10% FBS (Cat. No.: RM10432, HiMedia, Mumbai, India).

### CD8+ MAIT cells

The harvested cells were resuspended in PBS (Cat. No.: TS1006, HiMedia) and stained with viability dye (575V; Cat. No.: 565694, BD Biosciences, Franklin Lakes, USA) for 15 min at room temperature in the dark. Following the staining process, cells were washed with FACS staining buffer (Cat. No.: 554656, BD Biosciences, Franklin Lakes, USA). For surface phenotyping, cells were incubated with anti-human CD3 (APC-H7; Cat. No.: 560176, BD Biosciences), CD4 (BV421; Cat. No.: 562424, BD Biosciences, Franklin Lakes, USA), CD8 (FITC; Cat. No.: 555634, BD Biosciences, Franklin Lakes, USA), CD161 (RB705; Cat. No.: 757510, BD Biosciences), and TCR iVα7.2 (PE; Cat. No.: 566739, BD Biosciences, Franklin Lakes, USA) for gating and kept for 30 min at room temperature in the dark. The gating strategy used to identify MAIT cells is shown in **Figure 1**.

**Figure 1.**
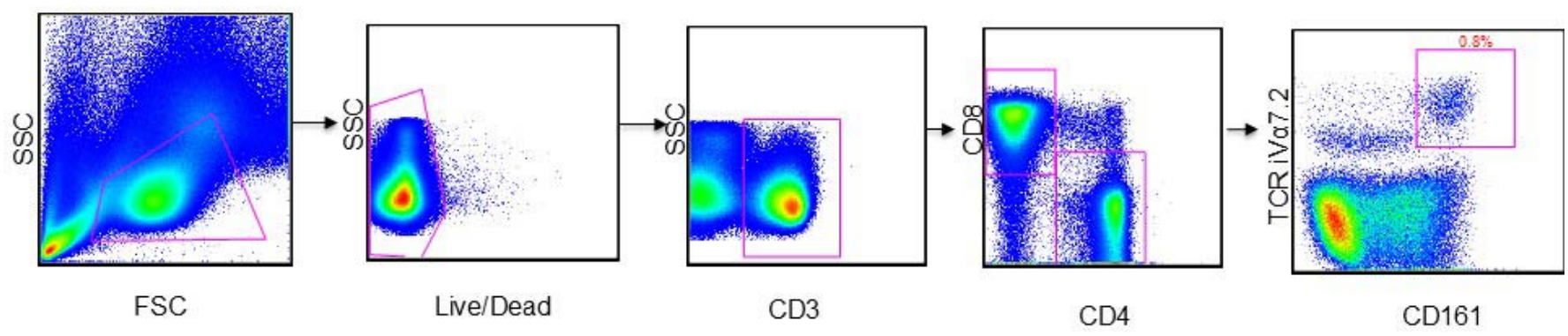
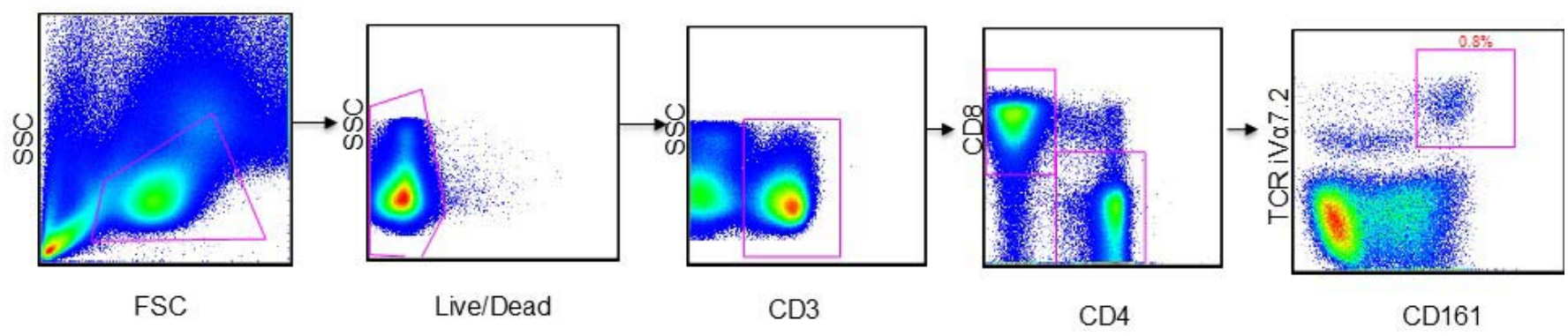
T cell and CD8+ MAIT cell immunophenotyping in pediatric dengue infection. Gating strategy to delineate CD4+ T cell and CD8+ T cell phenotypes. The singlets, live, CD3+CD4-CD8+CD161+TCR iVα7.2+ cells were defined as phenotypically distinguished peripheral CD8+ MAIT cells.

CD8+ MAIT cell gating was done sequentially. Doublets were excluded from the cells, and live cells were identified from viability-dye-negative events. T cells were identified as CD3+ cells; within the population CD4 were removed. CD8+ cells were selected, and within these, MAIT cells were defined as CD161+TCR iVα7.2+ **(Figure 1)**.

### Surface immunophenotyping

For surface staining, the activation markers CD38 (BV510; Cat. No. 563251, BD Biosciences, Franklin Lakes, USA), CD69 (PE-Cy7; Cat. No. 557745, BD Biosciences, Franklin Lakes, USA), and the inhibitory receptor PD-1 (CD279; AF647; Cat. No. 560838, BD Biosciences, Franklin Lakes, USA) were included in the antibody panel along with the gating antibodies. Following incubation, the cells were washed with FACS staining buffer, resuspended in PBS, and maintained at 4°C until acquisition.

### Intracellular cytokine staining

For the intracellular cytokine and functional panel, the cells were stimulated with ionomycin (500ng/ml; Cat No. 3561500100, Invitrogen, Thermo Fisher Scientific, OR, USA) and phorbol 12-myristate 13-acetate (PMA) (50ng/ml; Cat No. I24222, Invitrogen) for one hour in a CO_2_ incubator at 37°C. Brefeldin A (Cat. No. 555029, BD Bioscience) and Golgistop (Cat. No. 554724, BD Bioscience) were added to the tube kept for ICS and incubated for 5 hours. After the stimulation, add the antibodies for gating and wash with FACS staining buffer. The stimulated cells were fixed and permeabilised using cytofix/cytoperm (Cat. No.: 554714, BD Biosciences, Franklin Lakes, USA) according to the manufacturer’s instructions for 20 min at 4°C and washed with perm/wash buffer. The permeabilised cells were stained with antibodies against TNF-α (APC; Cat. No.: 554514, BD Biosciences, Franklin Lakes, USA) and GZB (PE-CF594, Cat. No.: 562462, BD Biosciences, Franklin Lakes, USA) for 30 min at 4°C in the dark. The cells were subsequently washed with perm/wash buffer and resuspended in PBS.

### Flow cytometry

Flow cytometry was performed using a BD FACSAria II Immunocytometric System (BD Biosciences, Franklin Lakes, USA) equipped with five lasers and multiple detection channels. Data analysis was performed using FlowJo for Windows, Ver.10.0.8 (FlowJo LLC, Ashland, OR, USA). At least 100,000 events were acquired for each sample.

### Statistical analysis

Flow cytometry data were analysed to determine the frequency of CD8+ MAIT cells and the expression levels of activation, cytokine, and cytotoxicity markers across the study groups. Data distribution was assessed, and non-parametric tests were applied wherever possible. Z-score-transformed values were used for the graphical representation. Data were summarised as medians and interquartile ranges. Continuous variables were compared across three groups using the non-parametric Kruskal-Wallis test with Dunn’s post hoc test, and resulting p-values were adjusted for multiple comparisons using the Holm method. *p*<0.05, were considered as significant and *\*\**<0.01, *\*\*\**<0.001, and *\*\*\*\**<0.0001 were used to determine significance. All the statistical analyses and figure generation were performed using Google Colab.

## Results

### Clinico-demographic characteristics of pediatric participants

We recruited 34 pediatric volunteers, including 22 children with dengue and 12 age-matched healthy controls (HC). The median age for both the healthy controls and dengue patients was 8.5 years, with males constituting 54.5% of the dengue group and 58.3% of healthy controls, with no difference in age or sex between the groups (**Table 1**). Samples were collected at a median of seven days after symptom onset (range 4-17). Fever was the most common presenting feature, followed by headache and abdominal pain (**Figure 2**). Based on the Panbio IgM/IgG ratio, 13 patients were classified as secondary dengue (59.1%) and nine as primary dengue (40.9%). Eight patients (36.4%) had dengue with warning signs (DWS+), while 14 (63.6%) had dengue without warning signs (DWS-), and no severe dengue was reported. We normalised laboratory parameters for comparison and found that patients with secondary pediatric dengue had significantly lower platelet counts than those with primary dengue. In contrast, other parameters such as WBC counts, AST, and ALT did not differ significantly across cohorts. When stratified by severity, DWS+ patients had higher serum creatinine than DWS- (p<0.05) (**Figure 2)**.

**Table 1:** Clinico-demographic characteristics of pediatric dengue study participants.

| **Characteristics** | **Dengue patients (n=22)** | **Healthy controls (HC) (n=12)** | **p value** |
|---|---|---|---|
| **Demographics** |  |  |  |
| Age, years, median (IQR) | 8.5 (6.0-10.8) | 8.5 (5.8-11.5) | 0.99 |
| Age, years, mean ± SD | 8.4 ± 3.5 | 8.4 ± 3.7 |  |
| Male | 12 (54.5) | 7 (58.3) |  |
| Female | 10 (45.5) | 5 (41.7) |  |
| **Dengue classification (WHO 2009), n (%)** |  |  |  |
| DWS+ | 8 (36.4) |  |  |
| DWS- | 14 (63.6) |  |  |
| **Serological infection status** |  |  |  |
| 2° dengue | 13 (59.1) |  |  |
| 1° dengue | 9 (40.9) |  |  |

**Footnotes:** Data are median (interquartile range) unless stated otherwise for categorical variables. p-value for age was determined by the Mann-Whitney U test. DWS+: dengue with warning signs; DWS-: dengue without warning signs; 1° dengue: primary dengue, 2° dengue: secondary dengue.

**Figure 2.**
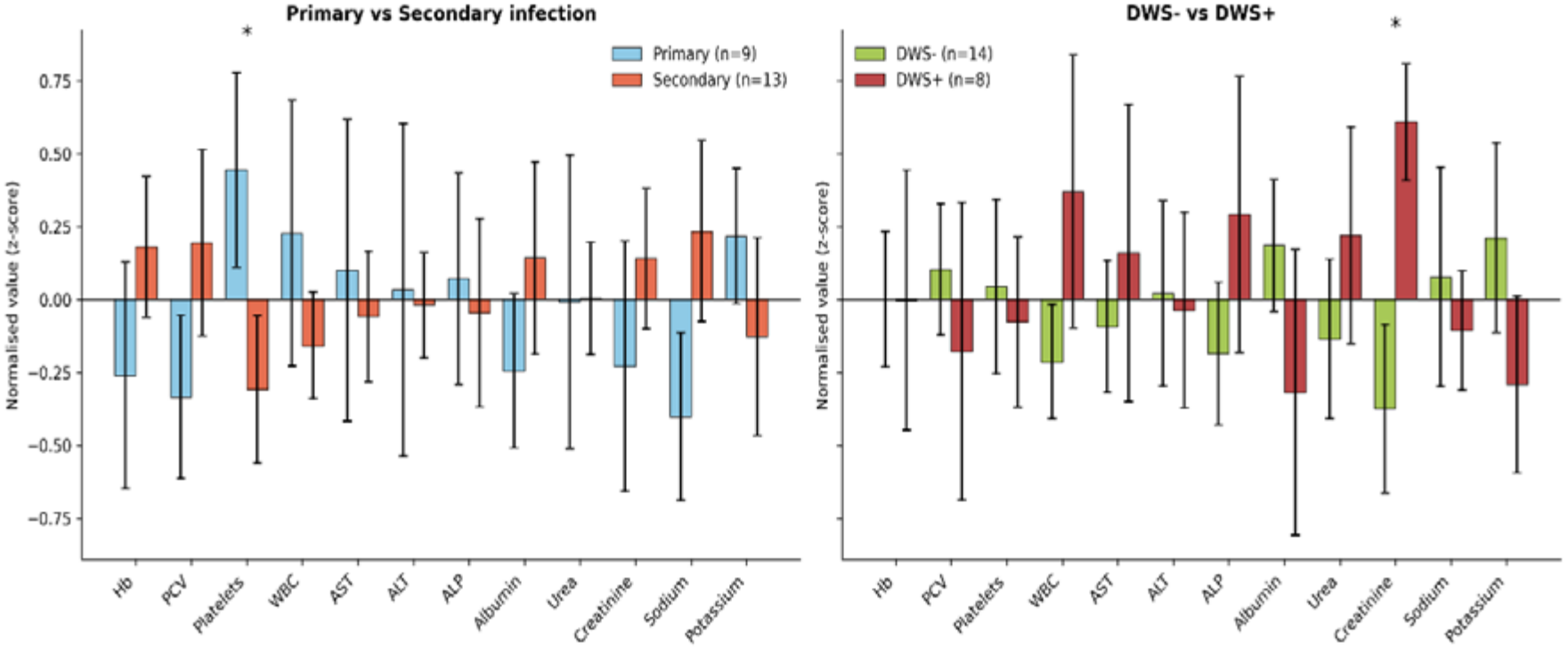
Laboratory parameters in pediatric dengue cohort stratified by infection and severity. The laboratory parameters were assessed across the indicated study groups, mainly primary dengue and secondary dengue, as well as dengue with warning signs and dengue without warning signs. The bars show the mean z-score of respective laboratory parameters following standardisation to facilitate comparison across variables with different measurement scales. * Considered significant, p<0.05, with the Mann-Whitney U test on the non-normalised value. **Footnotes:** Hb, hemoglobin; PCV, packed cell volume; WBC, white blood cells; AST, aspartate aminotransferase; ALT, alanine aminotransferase; ALP, alkaline phosphatase.

### Higher CD8+ T cell frequency in secondary dengue than in healthy controls

We first compared the frequencies of T-cell subsets in the unstimulated PBMCs in the pediatric dengue cohort as well as the healthy cohort. The frequency of the CD3+ T cells did not differ significantly among the three groups (p>0.05). By contrast, CD8+ T cells were significantly more frequent in secondary dengue than in healthy controls (p<0.001). The frequency in primary dengue was intermediate and did not differ significantly from either group **(Figure 3)**. When comparing the pediatric dengue cohort with the healthy controls, we found CD8+ T cells were 2.5-fold higher in the pediatric dengue patients than in HCs (18.4% vs 7.3%).

**Figure 3.** *Ex vivo* activation markers and PD-1 expression in conventional T cells in pediatric dengue infection. In the figure, the primary pediatric dengue (circle), secondary pediatric dengue (square), and healthy controls (triangle) were plotted. Percentages of CD3+, CD8+, activation and exhaustion markers were shown. The horizontal line indicates the median and interquartile range. Kruskal-Wallis followed by a post hoc Dunn test was performed to identify p-values. *p<0.05, **p<0.01, ***p<0.0001 considered significant. (p-values that remained significant after Holm correction for multiple comparisons were given in red) **Footnotes:** CD3, pan T cell marker; CD8, marker for CD8+ T cells; CD38+CD69+, early T cell activation marker; PD-1, inhibitory immune checkpoint receptor associated with T cell exhaustion or T cell activation.

### T cell activation in primary and secondary dengue

To characterise the T cell response in acute pediatric dengue infection, we measured the frequencies of the activation marker as well as the exhaustion marker PD-1 in unstimulated PBMCs in primary and secondary pediatric dengue as well as in healthy controls. The percentage of T cells co-expressing CD38 and CD69 was significantly higher in both primary (p<0.01) and secondary pediatric dengue (p<0.001) as compared to the healthy controls **(Figure 3)**. PD-1+ T cells, however, showed a different pattern (p>0.05). PD-1+ T cells were increased only in secondary dengue vs HCs. Primary dengue showed an intermediate expression with no significant difference between the HC (p>0.05) and secondary dengue (p>0.05) **(Figure 3)**. When pooled, overall PD-1-expressing cells in the dengue cohort were 5.2-fold higher than in the healthy controls, suggesting a gradient rather than restriction to secondary dengue alone. Early activation CD38+CD69+ was thus a feature of both primary and secondary dengue, while PD-1 upregulation on T cells was detectable only in secondary dengue.

### CD8+ MAIT cell activation in primary and secondary dengue

To understand the response of CD8+ MAIT cells during dengue, we have examined the co-expression of CD161+TCR iVα7.2+ on CD8+ T cells and the expression of activation and exhaustion in this subset. The frequency of CD161+TCR iVα7.2+CD8+ MAIT cells were modestly higher in the children with primary pediatric dengue group than in HCs (p>0.05), whereas the children with secondary dengue group did not differ significantly from HCs (p>0.05). In addition, there was a marked increase in the activation of the CD8+ MAIT cells. The percentage of the CD38+CD69+CD8+ MAIT cells were significantly higher in both primary and secondary dengue groups than in HCs (both p<0.001), with a median of roughly 9% in each cohort. Furthermore, PD-1 was higher in all the groups (median = 74-81%) but was not found to be significantly different across any group **(Figure 4)**. Thus, both dengue groups had higher frequencies of activated CD8+ MAIT cells than controls, without significant differences in total CD8+ MAIT cell frequency or PD-1 expression **(Figure 4)**.

**Figure 4.**
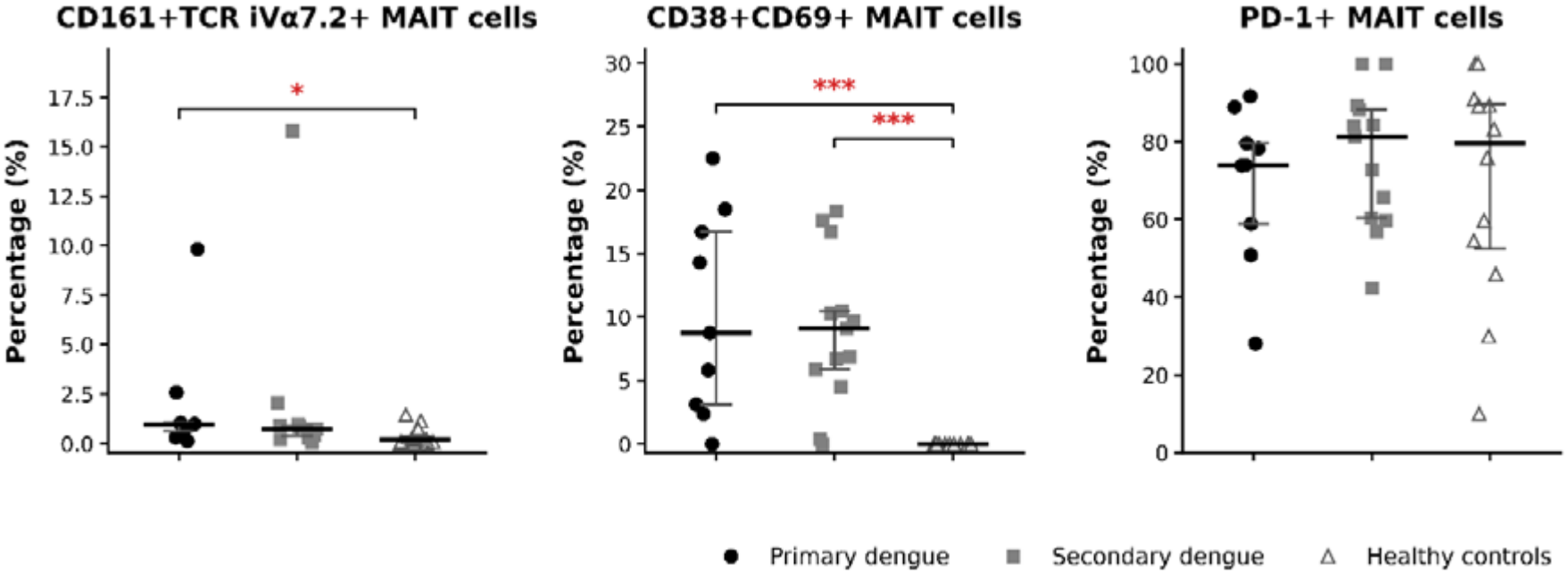
*Ex vivo* CD8+ MAIT cell frequency and activation phenotype in pediatric dengue infection. In the figure, the primary pediatric dengue (circle), secondary pediatric dengue (square), and healthy controls (triangle) were plotted. Percentages of CD161+TCR iVα7.2+CD8+ MAIT cells and activation and exhaustion markers were shown. The horizontal line indicates the median and interquartile range. Kruskal-Wallis followed by a post hoc Dunn test was performed to identify p-values. *p<0.05, **p<0.01, ***p<0.0001considered significant. (p values that remained significant after Holm correction for multiple comparisons were given in red) **Footnotes:** CD161+TCR iVα7.2+, marker for the conventional CD8+ MAIT cells; CD38+CD69+, early T cell activation marker; PD-1, inhibitory immune checkpoint receptor associated with T cell exhaustion/activation.

### Granzyme B expression was increased in the pediatric dengue cohort following non-specific PMA/ionomycin stimulation

Given that the CD8+ MAIT cells are accompanied by alterations in effector molecule expression, PBMCs were stimulated with PMA/ionomycin to assess their inducible effector capacity independently of antigen-specific receptor engagement and intracellular GZB and TNF-α were measured **(Figure 5)**. After the stimulation, the total T cell and CD8+ T cell frequencies were not found to be statistically different between groups. GZB-positive T cells were significantly more frequent in both dengue groups than in healthy controls. The median fraction of GZB+ T cells was higher in the secondary (33%) than in the primary dengue cohort (15%). The frequency of TNF-α+ T cells after PMA/ionomycin co-stimulation did not differ among HC, primary, and secondary dengue **(Figure 5A)**. A similar pattern was observed in the CD8+ MAIT cells. The percentage of CD8+ MAIT cells after stimulation did not differ among the groups, but the percentage of GZB+CD8+ MAIT cells was significantly higher in the primary dengue (p<0.01) and secondary dengue (p<0.001) groups as compared to HCs **(Figure 5B)**. As in conventional T cells, the TNF-α+ T cells were also not significantly different in CD8+ MAIT cells in all three groups. After stimulation, GZB-positive cells were more frequent in both T cell populations in children with dengue, with no significant differences in TNF-α positivity.

**Figure 5.**
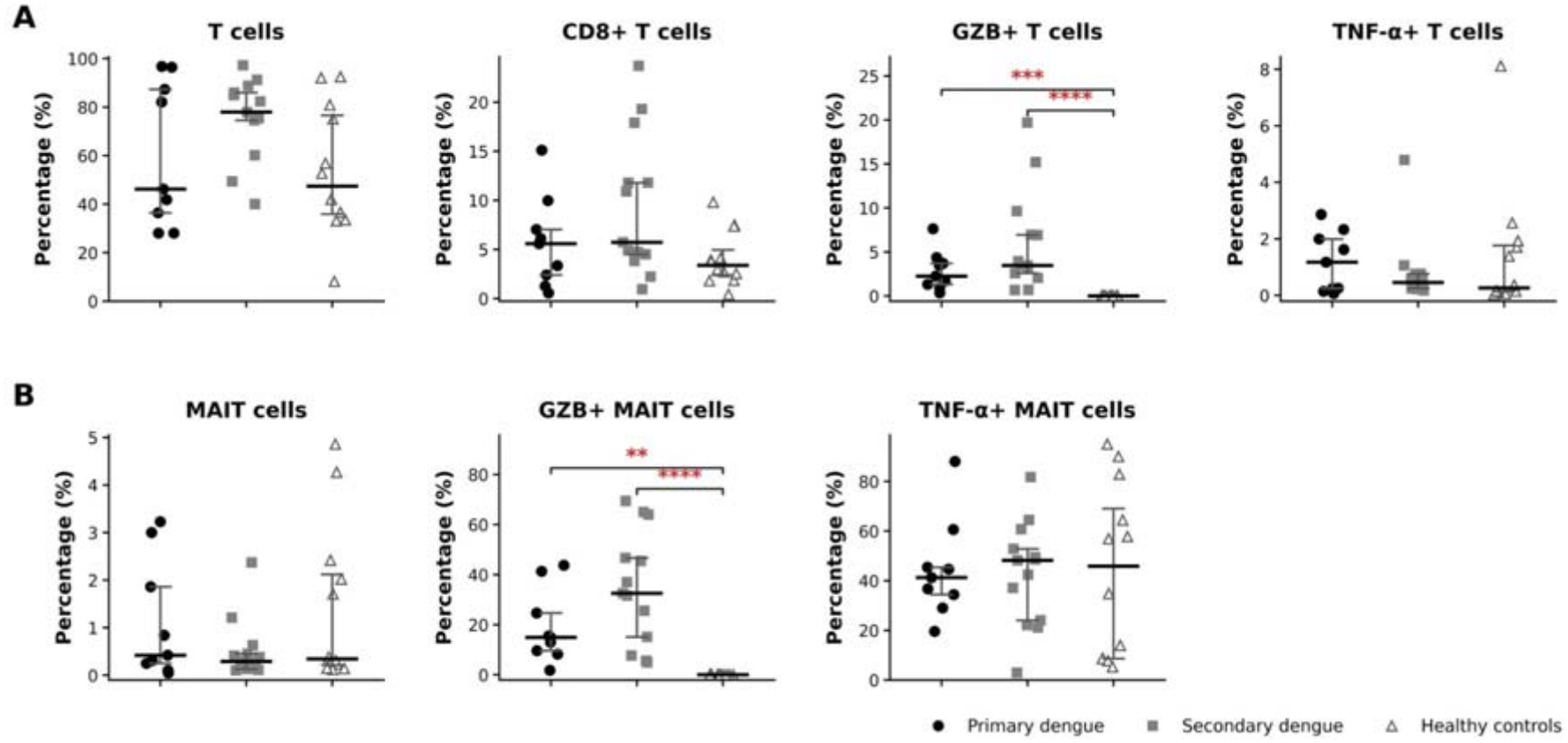
Intracellular GZB and TNF-α in conventional T cells and CD8+ MAIT cells after PMA/ionomycin-mediated stimulation in pediatric dengue infection. In the figure, the primary pediatric dengue (circle), secondary pediatric dengue (square), and healthy controls (triangle) were plotted. (A) Percentage of total T cells, CD8+ T cells, GZB+, and TNF-α+ cells among the conventional T cells; (B) Percentage of total T cells, CD8+ T cells, GZB+, and TNF-α+ cells among the CD8+ MAIT cells. The horizontal line indicates the median and interquartile range. Kruskal-Wallis followed by a post hoc Dunn test was performed to identify p-values. *p<0.05, **p<0.01, ***p<0.0001 considered significant. (p-values that remained significant after Holm correction for multiple comparisons were given in red) **Footnotes:** GZB+ T cell, T cell expressing GZB indicating the cytotoxic potential; TNF-α+ T cells, T cells expressing tumour necrosis factor-α; CD8+ MAIT cells, cells expressing the CD161+TCR iVα7.2+ marker; T cell, cells expressing surface CD3.

### T cell and CD8+ MAIT cell responses by warning-sign status

To determine whether the CD8+ MAIT cell immune alteration was associated with clinical severity, we have classified the samples based on WHO classification into DWS-, DWS+, and healthy controls **(Figure 6)**. In unstimulated PBMCs, the study observed higher expression of CD8+, CD38+CD69+ T cells as well as CD38+CD69+CD8+ MAIT cells in DWS− and DWS+ pediatric dengue patients **(Figure 6A)**. In contrast, the CD3+ T cells, PD-1+ T cells, total CD8+ MAIT cells, and PD-1+CD8+ MAIT cells were not significantly different across the groups. Similarly, following PMA/ionomycin stimulation, the percentages of total T cells, CD8+ T cells, TNF-α+ cells, CD8+ MAIT cells, and TNF-α+CD8+ MAIT cells were comparable between the groups, while GZB+ T cells as well as GZB+CD8+ MAIT cells were also higher in the dengue cohort **(Figure 6B)**. No significant differences in these immune readouts were detected between children with DWS+ and DWS-.

**Figure 6.**
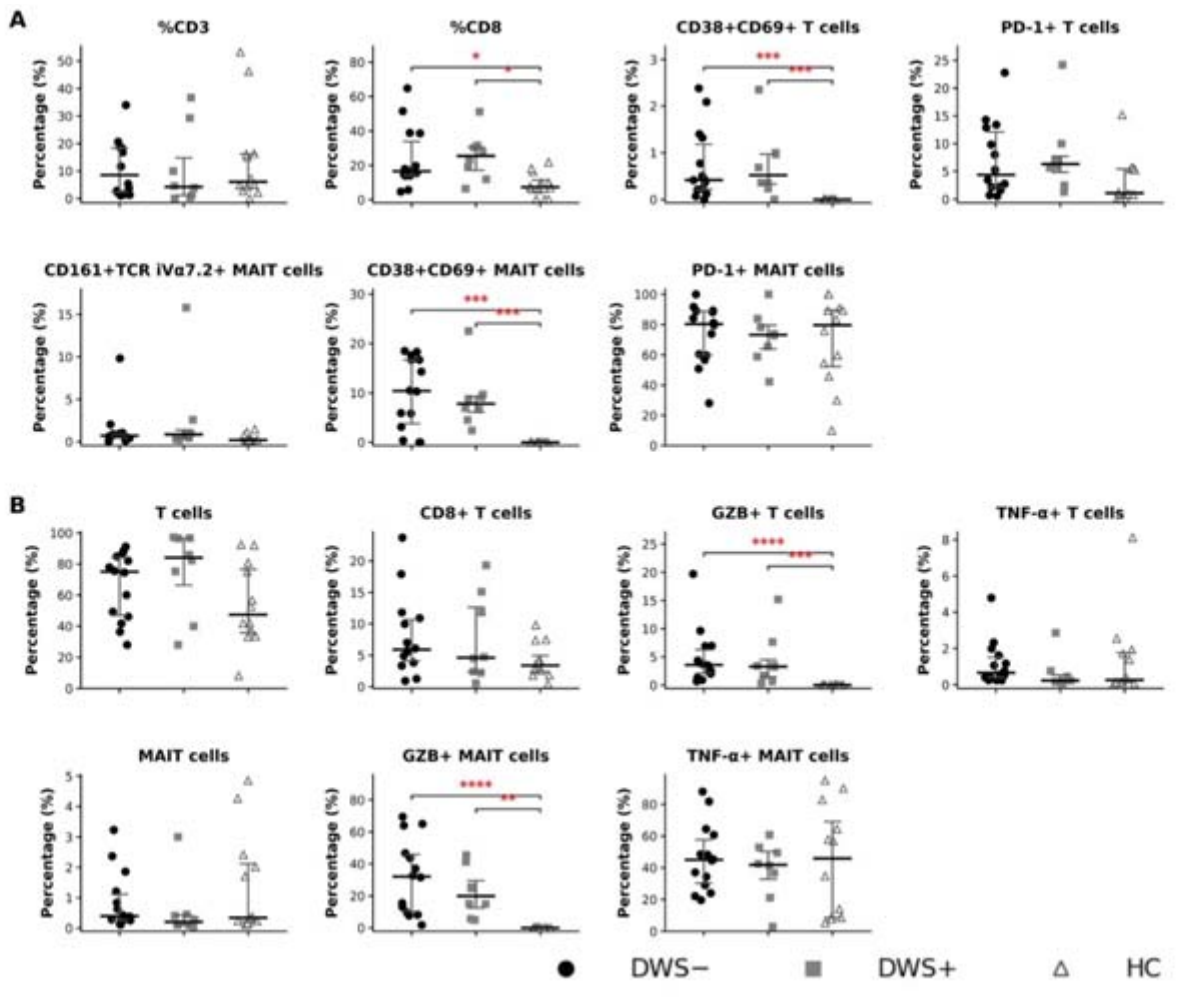
Immune measurements grouped by clinical severity in children with DWS-, DWS+, and healthy controls. (A) Percentage of CD3+, CD8+ T cells, CD8+ MAIT cells, activation, as well as the exhaustion marker in both the conventional T cell population and CD8+ MAIT cells in unstimulated PBMCs. (B) Percentage of CD3+, CD8+ T cells, CD8+ MAIT cells, as well as GZB+ and TNF-α+ cells in PMA/ionomycin-stimulated PBMCs. The horizontal line indicates the median and interquartile range. Kruskal-Wallis followed by a post hoc Dunn test was performed to identify p-values. *p<0.05, **p<0.01, ***p<0.0001considered significant. (p-values that remained significant after Holm correction for multiple comparisons were given in red). **Footnotes:** CD8, marker for CD8+ T cells; GZB+ T cell, T cell expressing GZB, indicating the cytotoxic potential; TNF-α+ T cells, T cells expressing tumour necrosis factor-α; CD8+ MAIT cells, cells expressing the CD161+TCR iVα7.2+ marker; T cell, cells expressing CD3 surface marker.

## Discussion

CD8+ MAIT cells are a distinct innate-like T cell subset occupying ~5-10% of the total T cell population in healthy adults (16,19). We identified circulating CD8+ MAIT cells phenotypically, without MR1 tetramer confirmation. The findings demonstrated an increase in CD8+ MAIT cell activation, along with higher expression of GZB-positive MAIT cells as well as T cells. The alterations were observed in both primary and secondary dengue cohorts but were not found to be significantly associated with clinical severity. In addition, CD8+ MAIT cells were more frequent in primary dengue, while an increase in CD8+ T cells and PD-1-expressing T cells was most pronounced in secondary dengue, although neither differed significantly from primary dengue. The secondary infection may be suggestive of a broader adaptive immune response based on the prior infection. In conclusion, these findings indicate that acute dengue infection is associated with mobilisation of the innate-like lymphocyte responses and an enhanced cytotoxic potential, but these changes do not appear to distinguish clinical severity in the study cohort (3,20,21).

The higher co-expression of CD38 and CD69 on the circulating T cells and MAIT cells indicates lymphocyte activation during the acute dengue infection. Healthy controls had a lower frequency of CD38+CD69+ MAIT cells than the dengue groups, which supports a role for MAIT cells in the systemic immune response to acute DENV infection (10,11). CD69 is an early activation marker associated with cellular activation, while expression of CD38 is associated with cellular activation as well as metabolic changes. In contrast, the frequency of the CD8+ MAIT cells was low in all groups. Within this low range, frequency was numerically higher in children with primary dengue than in healthy controls, whereas secondary dengue showed an intermediate frequency that did not differ significantly between the groups. This might reflect the difference in the immunological environment created by prior dengue exposure (14,22).

Unlike the conventional T lymphocytes, which predominantly recognise peptide antigen presented by classical major histocompatibility complex molecules, MAIT cells recognise MR1-presented riboflavin-derived metabolites. Nonetheless, viruses like dengue do not possess a riboflavin biosynthetic pathway to generate these ligands; unlike bacterial pathogens, direct recognition of antigen might not be the principal mechanism behind MAIT cell activation during infection. Instead, MAIT cells can undergo cytokine-mediated activation independent of direct T cell receptor engagement. Pro-inflammatory cytokines IL-18 and IL-12, together with type 1 interferon, are implicated in MAIT cell activation. These cytokines can induce MAIT cell activation markers as well as promote effector functions, including cytotoxic molecule production. Given the inflammatory milieu of acute dengue, cytokine-driven activation represents a plausible explanation for the increased frequency of activated MAIT cells observed in this cohort (16,23). Nevertheless, because we did not directly measure cytokine concentrations or MR1-dependent activation, this mechanism remains speculative and warrants further validation.

In the study, we have observed that CD8+ MAIT-cell activation was broadly comparable between primary and secondary infection, with both groups exhibiting a similar median frequency of CD38+CD69+ in CD8+ MAIT cells. This suggests that MAIT-cell activation may represent a relatively conserved component of the dengue-associated early immune response, rather than a response strongly influenced by prior infections. Also, given their innate-like characteristics as well as their capacity to respond rapidly to inflammatory cytokines, MAIT cells might act as a key member of host early immune surveillance before the development of fully developed adaptive immune responses in the paediatric cohort. The comparable activation observed across the infection cohort in the study is consistent with the established reports and is sufficient to elicit an immune response irrespective of prior dengue infection (24–26). Nevertheless, a longitudinal study is necessary to determine the kinetics, magnitude, as well as persistence of the activation response across the dengue cohort.

The expression of PD-1 demonstrated a distinct pattern between conventional T cells and MAIT cells. PD-1 expression on the conventional T cells was significantly higher in secondary dengue infection than in healthy controls, whereas PD-1+ MAIT cells remained consistent across the group. The increased frequency of PD-1+ T cells in secondary infection may reflect the greater degree of lymphocyte activation with repeated dengue exposure; however, the difference from primary dengue was not significant. Secondary dengue infection is immunologically complex and involves memory of previously established adaptive immunity (27,28). The concurrent expansion of CD8+ cells in this investigation observed in the secondary infection is consistent with this altered cellular response. PD-1 is an inhibitory immune checkpoint expressed following lymphocyte activation and plays an important role in regulating T cells, limiting excessive inflammation and maintaining peripheral tolerance. Even though PD-1 expression is associated with immune exhaustion in chronic infection, in acute infection like dengue, it might represent a physiological mechanism of immune regulation (10,29). Therefore, the increased PD-1 expression observed in the secondary dengue conventional T cells during secondary infection should not be taken as evidence of functional exhaustion. In contrast, the high proportion of PD-1 expression among CD8+ MAIT cells in all the cohorts suggests that PD-1 expression was consistently high at baseline in this population. Unlike conventional T cells, where PD-1 expression increased with antigenic stimulation, CD8+ MAIT cells exhibit a distinct immune checkpoint profile associated with their innate-like effector characteristics. Consequently, PD-1 expression alone may have limited discriminatory value for identifying the dengue-induced infection or functional exhaustion in CD8+ MAIT cells. Similarly, Consistent PD-1 expression between healthy and dengue cohorts is indicative of its limited role in acute activation (30).

The functional assessment of cells and CD8+ MAIT cells following the polyclonal stimulation revealed a prominent difference in the cytotoxic potential between the dengue cohort and healthy controls. Both populations demonstrated an increase in GZB-expressing cells following ionomycin/PMA co-stimulation. GZB is a major cytotoxic effector molecule stored in granules of cytotoxic lymphocytes and contributes to granule-mediated apoptosis (31). It is relevant to antiviral immunity because cytotoxic lymphocytes can eliminate the DENV-infected cells through the coordinated release of perforin and GZB (32,33). Interestingly, the highest frequency of GZB-expressing MAIT cells was seen in the secondary dengue but did not reach statistical significance, which may suggest a tendency towards enhanced cytotoxic capacity after prior DENV infection.

An important consideration in this study when interpreting the functional findings is the nature of stimulation used. PMA and ionomycin activate intracellular signalling downstream of the TCR and bypass the conventional receptor engagement (34). Consequently, the observed GZB positivity reflects a response to polyclonal stimulation and does not demonstrate dengue-specific cytotoxicity. Thus, the GZB response represents the difference in activation, differentiation or effector readiness in the acute infection. In contrast to the increased GZB response, TNF-α production did not demonstrate a significant difference between cohorts. While GZB expression indicates cytotoxic effector potential, TNF-α represents an important inflammatory mediator involved in the regulation of antiviral response and inflammatory signalling (32,35). The absence of the corresponding increase in TNF-α indicates functional alterations observed in this study were not characterised by uniform enhancement of all effector functions. However, since the PMA/ionomycin stimulation does not reproduce physiological antigen recognition, the finding should not be interpreted as evidence of functional exhaustion.

Despite these differences in cellular activation and functional characteristics, we detected no significant differences in the measured markers between children with and without warning signs. This comparison cannot establish whether CD8+ MAIT cell changes are associated with clinical severity. The small sample, with no severe cases and only eight children with warning signs, limits the power to detect modest biological differences, and the results should be interpreted cautiously.

Several limitations should be considered when interpreting these findings. First, the relatively small sample size and cross-sectional design limit the assessment of temporal changes in MAIT cell activation and cytotoxic effector functions. Furthermore, the lack of follow-up of MAIT cell activation to convalescence or the critical phase precludes the evaluation of the duration of GZB expression and its ability to predict disease severity. In addition, the PRNT or neutralisation data were not available, as well as the dengue serotype, which limits the role of viremia in dengue. Moreover, the functional data were derived from polyclonal PMA/ionomycin, which shows intrinsic capacity but not physiological, TCR-dependent, or cytokine-driven activation. Our study phenotypically characterised only CD8+CD161+TCR iVα7.2+ cells, and not MR1-5-OP-RU tetramer-stained MAIT cells.

In conclusion, the study demonstrates MAIT-cell activation and increased inducible GZB expression in MAIT cells and conventional T cells during acute dengue infection. These responses were broadly comparable between the primary and secondary dengue but were not significantly associated with disease severity. Moreover, secondary dengue was characterised by the expansion of CD8+ T cells and an increased number of PD-1-expressing cells, indicating a difference in adaptive immune-cell activation. Overall, our findings provide insights into dengue-associated MAIT cell activation and cellular changes. Future studies involving a larger sample size and longitudinal monitoring of MAIT cells are warranted to better characterise the immune cell dynamics. In addition, the study needs to include cytokine profiling as well as DENV-specific functional assays to unveil the role of diverse inflammatory cascades in dengue infection.

## Data Availability

Data will be provided by the authors on request

## Acknowledgements

The authors thank all the national and international members of the Infectious Diseases Society of India (IDSI), Chennai, for extending insightful discussions as well as logistical support.

## Author contributions

A.R.A., A.M., M.L., and E.M.S. designed the study and were responsible for conceptualisation and data curation. A.R.A., M.A., S.S., S.M.P., K.P., P.B., Y.K.Y., S.G., V.S., T.T., S.R., S.P.R., H.B., M.L., V.V., A.M., and E.M.S. conducted the analysis and were responsible for methodology, formal analysis, validation, and visualisation. A.R.A., K.P., M.L., and E.M.S. wrote the first draft of the manuscript. All authors reviewed and approved the manuscript for submission.

